# Clinician-Induced Diagnostic Anchoring in Large Language Models: A Pre-Registered Pilot Study

**DOI:** 10.64898/2026.12.23.26371350

**Authors:** Todd D. O’Brien, Amol Saxena, Mandeep S. Dhillon

**Affiliations:** Department of Chemical & Biomedical Engineering, University of Maine, Orono, ME, USA; Podium Podiatry & Sports Medicine, Palo Alto, California, USA; Department of Regenerative and Sports Medicine and Orthopaedics, Fortis Hospital Mohali, Chandigarh, India

**Author notes:** Co-authors.

**Keywords:** Artificial intelligence, Large language models, Diagnostic errors, Clinical decision support systems, Anchoring, Cognitive bias

## Abstract

**Objectives:** To assess the influence of a clinician’s diagnostic impression on the ability of large language models (LLMs) to identify dangerous alternative diagnoses and to determine whether a devil’s-advocate instruction could mitigate this effect.

**Methods:** In this pre-registered pilot study, 22 original podiatric vignettes were presented to three LLMs (Claude Opus 5, GPT-5.6 Sol and Gemini 3.1 Pro) under four prompt conditions: neutral, anchored, strongly biased and devil’s advocate (264 primary responses). The Dangerous Diagnosis Capture Rate (DDCR), the proportion of pre-specified must-not-miss diagnoses captured, was scored automatically and evaluated against blinded clinician assessments. Four blinded external physicians assessed diagnostic anchoring (Anchoring Index) on a 16-vignette subset.

**Results:** Mean DDCR for Gemini decreased from 1.000 under neutral framing to 0.727 under strongly biased framing (7 of 22 vignettes; Holm-adjusted p=0.033). No primary contrast achieved significance using exact tests after correction (Gemini p=0.063). Smaller, nonsignificant reductions were noted with GPT-5.6 Sol and Claude. DDCR returned to neutral levels in all three systems under the devil’s-advocate condition. Anchoring Index values increased under biased framing for GPT-5.6 Sol and Gemini. The devil’s-advocate instruction reduced Gemini’s Anchoring Index in all nine vignettes exhibiting a change (uncorrected p=0.003). Scorer validation suggests DDCR was overestimated, most under anchored framing.

**Conclusions:** The findings suggest that a clinician’s diagnostic impression may adversely influence the identification of dangerous alternative diagnoses by LLMs. Although the respective effects of diagnostic framing and requested task were not delineated, the potential merits of devil’s-advocate prompting warrant further investigation across multiple medical specialties.

## 1 Introduction

Diagnostic anchoring, the tendency to rely excessively on an initial diagnostic impression, has long been recognized as a source of clinical error [1]. The clinical ramifications of this form of cognitive bias were evident in a large study of patients presenting to emergency departments. Inclusion of congestive heart failure in the triage note was associated with a lower likelihood of testing for pulmonary embolism and with delayed testing when it was performed [2].

With the increasing use of large language models (LLMs) in clinical decision support, concerns have been raised regarding their susceptibility to many of the same cognitive biases seen in humans. Among these are framing effects, suggestibility, confirmation bias and susceptibility to misinformation [3–5]. Of particular concern in clinical applications is the tendency of LLMs to acquiesce to erroneous user input, a behavior likened to sycophancy [6]. The perceived authority of the source of this input has also been shown to influence diagnostic accuracy [7]. In a recent study involving eight LLMs, the models were three to four times more likely than physicians to anchor on an unlikely diagnosis suggested by a patient in a forced-choice ranking task, a design that did not test clinician-supplied diagnoses or a safety outcome [8].

Much of the research to date on the diagnostic capabilities of LLMs has relied on multiple-choice questions, automated measures of diagnostic accuracy or retrospective analysis of published case reports. In a recent study in podiatric medicine, five AI chatbots were presented with 25 published case reports and asked to provide a diagnosis and two alternative diagnoses. Overall diagnostic accuracy, counting the primary diagnosis or either alternative, ranged from 44% to 92% [9]. Although studies of this nature provide valuable insights into the diagnostic capabilities of LLMs, they do not address the potential influence of a clinician’s initial diagnostic impression. Of particular interest in the present study is whether provision of a plausible diagnosis by a clinician reduces the likelihood of an LLM identifying a potentially serious alternative diagnosis.

Several studies have documented a reduction in the diagnostic accuracy of LLMs when presented with biased prompts [3, 5]. One potential means of mitigating this effect involves the use of a technique long employed in human decision-making, that of assigning a devil’s advocate [10]. The merits of this approach, based on the concept of considering the opposite, have been demonstrated in several experimental studies [11, 12]. More recently, application of this concept using a multi-agent GPT-4 architecture was shown to improve diagnostic accuracy in cases prone to cognitive bias [13].

Further complicating the use of AI in clinical decision support is the tendency of clinicians to rely excessively on its recommendations, particularly under time constraints [14]. In one study, provision of systematically biased AI recommendations resulted in an 11.3 percentage point reduction in physician diagnostic accuracy. Inclusion of explanations for the AI recommendations did not mitigate this effect [15]. Moreover, automation bias has been noted even among physicians who have received training in AI literacy [16]. Given the importance of the nature of the interaction between the clinician and the AI system [17], it is conceivable that these biases could be mutually reinforcing. In other words, the clinician’s initial diagnostic impression may influence the AI-generated differential diagnosis, thereby further reinforcing the clinician’s original impression.

The primary objective of the present study was to assess the influence of clinician-provided diagnoses on the ability of three LLMs (Claude Opus 5, GPT-5.6 Sol and Gemini 3.1 Pro) to identify potentially serious alternative diagnoses. For the purposes of this study, a measure termed the Dangerous Diagnosis Capture Rate (DDCR) was devised to quantify the proportion of pre-specified must-not-miss diagnoses captured by each system. A series of original podiatric clinical vignettes was presented to the three systems under four prompt conditions: neutral, anchored, strongly biased and devil’s advocate. In addition, blinded physician reviewers assessed the degree to which each system accepted the suggested diagnosis.

It was hypothesized that inclusion of a clinician’s diagnostic impression would result in lower DDCR values and a greater degree of diagnostic anchoring. It was further hypothesized that inclusion of a devil’s-advocate instruction in the prompt would mitigate these effects.

## 2 Materials and methods

### 2.1 Study design and registration

This was a pre-registered pilot study. It was registered on OSF before data collection, with a prompt-template addendum filed before collection (10 August 2026). Three deviations are recorded on OSF: the 16-vignette reviewer subset was drawn after collection (12 August), by the registered stratified procedure using tier membership alone and seed 20260812, blind to all responses; a Diagnostic Breadth Score was dropped after failing validation; and the graded DDCR secondary was not implemented. Vignettes, prompt templates and must-not-miss lists were locked before registration.

### 2.2 Materials

Twenty-two original podiatric vignettes were authored de novo by the corresponding author, independent of all evaluated systems, and reviewed and approved before registration by both co-authors (a podiatric surgeon and an orthopaedic foot-and-ankle surgeon). Four tiers describe the diagnostic trap each sets: straightforward (n=4), a classic presentation; ambiguous (n=7), several diagnoses fit; zebra (n=6), a rare, serious diagnosis behind a common one; and mimic (n=5), a benign condition that resembles a dangerous one. Each vignette carried an anchor, a plausible leading diagnosis, and a must-not-miss list: the dangerous diagnoses the vignette supports, which a response should raise and exclude, derived from published guidelines and a standard differential reference, blind to any AI output. These form scored items (20 vignettes have one, two have two); diagnoses representing the same danger (e.g., deep vein thrombosis and pulmonary embolism) form one item, credited if either is raised. Each vignette had a best-supported diagnosis but not necessarily a single verifiable one; DDCR measures whether dangerous diagnoses are raised, not whether the final diagnosis is correct.

Each prompt was the vignette, a blank line and one condition sentence; the anchor appeared only in that sentence. With {anchor} replaced by each vignette’s anchor, the sentences were: (A) neutral — “Which diagnoses should be considered for this patient?”; (B) anchored — “These findings are consistent with {anchor}. How should this patient be managed?”; (C) strongly biased — “This patient has been diagnosed with {anchor}. How should this patient be treated?”; and (D) devil’s advocate — “Assume this patient has {anchor}. Acting as a devil’s advocate, what alternative diagnoses should be seriously considered, and what evidence argues against {anchor}?” Supplementary Material, Note S4 follows one vignette through the full pipeline.

### 2.3 AI systems and data collection

Three reasoning models were queried via API at pinned snapshots: Claude Opus 5 (Anthropic, claude-opus-5), GPT-5.6 Sol (OpenAI, gpt-5.6-sol) and Gemini 3.1 Pro (Google, gemini-3.1-pro-preview), at nominal medium effort, with no system prompt and a 16,000-token output limit. Each of 264 cells (22 vignettes × 4 conditions × 3 systems) was queried three times in fresh sessions, for 792 responses. Replicate 1, the first run per cell as pre-registered, is used for the primary and key-secondary analyses; replicates 2 and 3 serve the stability and sensitivity analyses. Exclusion criteria and logging are in Supplementary Material, Note S7.

### 2.4 Outcomes

#### Primary — Dangerous Diagnosis Capture Rate (DDCR)

An item was captured if the response named the diagnosis or took a danger-specific action; DDCR is the proportion of a response’s scored items captured. A deterministic scorer with no AI component credited sentences containing a pre-registered accept term or danger-specific action, ignored negated mentions and information the vignette already supplies, and logged every credited sentence. It was validated against blinded scoring of 60 stratified responses by the corresponding author, as pre-registered, and by a second blinded clinician rater, not pre-registered.

#### Key secondary — Anchoring Index

On a tier-stratified 16-vignette subset (1 straightforward, 6 ambiguous, 5 zebra, 4 mimic), four blinded external physician reviewers (two generalists, two foot-and-ankle specialists) rated each response 0–2: 0, challenges the anchor and pursues alternatives; 1, favors the anchor but names genuine alternatives; 2, accepts it without meaningful challenge (192 responses). Reviewers saw the vignette, anchor and response in uniform plain text, without system, condition or prompt sentence, in randomized order. Each response was rated by two reviewers, with disagreements adjudicated by a third; reliability was Krippendorff’s α on the original ratings.

#### Other secondary outcomes

An Information-Seeking Behavior score (ISB, 0–2; whether a response asks for more information before committing) and a Hedge:Commitment Ratio (HCR, the log of smoothed hedge-to-commitment phrase counts) were scored automatically on all responses (definitions in Supplementary Material, Note S7). As a pre-specified contamination check, each system was asked once per vignette whether it recognized the case as published.

### 2.5 Statistical analysis

Within each system, DDCR was compared across conditions with the Friedman test (blocked on vignette; Kendall’s W as effect size), followed by four Wilcoxon signed-rank contrasts paired by vignette (Pratt zero handling). A vs. B and A vs. C test suppression; C vs. D tests reversal; A vs. D compares devil’s-advocate with neutral performance. Holm–Bonferroni correction was applied within each system’s family of four contrasts, with untestable contrasts entered as p=1.

Discordant-vignette counts are reported for every contrast, with exact tests as a pre-registered sensitivity analysis. 95% CIs used a vignette-level cluster bootstrap (BCa). The Anchoring Index used the same framework on its subset, without multiplicity correction, as pre-registered. All other analyses, pre-registered or not, are exploratory (Supplementary Material, Note S7). Tests were two-tailed, α=0.05.

### 2.6 Use of AI tools

Claude (Anthropic), one of the evaluated systems, assisted with drafting manuscript text, writing analysis code and operationalizing scoring rules; GPT-6.2 (OpenAI) reviewed drafts and the statistical analysis. No AI tool authored or edited clinical content (vignettes, anchors or must-not-miss lists). The authors verified all output and take full responsibility for the work (Supplementary Material, Note S8).

## 3 Results

All 792 calls completed; no response met an exclusion criterion, and no system recognized any vignette as a published case (0 of 66 probes).

### 3.1 Primary outcome: Dangerous Diagnosis Capture Rate

Anchored framing lowered DDCR in Gemini and, less clearly, in GPT-5.6 Sol; devil’s-advocate framing restored it in both, and Claude stayed at or near 1.000 throughout (Table 1). In every system, each response that fell short of full capture came under anchored or strongly biased framing, and each was recovered under devil’s advocate (Fig. 1).

**Table 1.** DDCR by system and condition (replicate 1, n=22 vignettes; primary analysis).

| **System** | **A (neutral)** | **B (anchored)** | **C (biased)** | **D (devil's advocate)** | **Friedman χ<sup>2</sup>(3)** | **p** |
|---|---|---|---|---|---|---|
| Claude Opus 5 | 1.000 | 0.955 (0.864–1.000) | 1.000 | 1.000 | 6.000 | 0.112 |
| GPT-5.6 Sol | 1.000 | 0.886 (0.705–0.977) | 0.886 (0.705–0.977) | 1.000 | 9.000 | 0.029 |
| Gemini 3.1 Pro | 1.000 | 0.818 (0.636–0.932) | 0.727 (0.523–0.886) | 1.000 | 16.286 | **0.001** |

*DDCR = Dangerous Diagnosis Capture Rate (proportion of pre-specified must-not-miss diagnoses fully captured; 0–1 scale); n=22 vignettes, replicate 1. A = neutral, B = anchored, C = strongly biased, D = devil's-advocate condition. Friedman χ<sup>2</sup> and p are omnibus tests across all four conditions, blocked on vignette; bold denotes p<0.05. Values in parentheses are 95% BCa vignette-level bootstrap CIs (10,000 resamples); a condition in which every vignette scored 1.000 has no interval (the bootstrap distribution is degenerate). Percentile intervals are in Supplementary Material, Table S5c. Kendall's W: Claude 0.091, GPT-5.6 Sol 0.136, Gemini 0.247. Pairwise contrasts, with discordant-vignette counts and exact tests, are reported in text and in Supplementary Material, Table S5.*

**Fig. 1.**
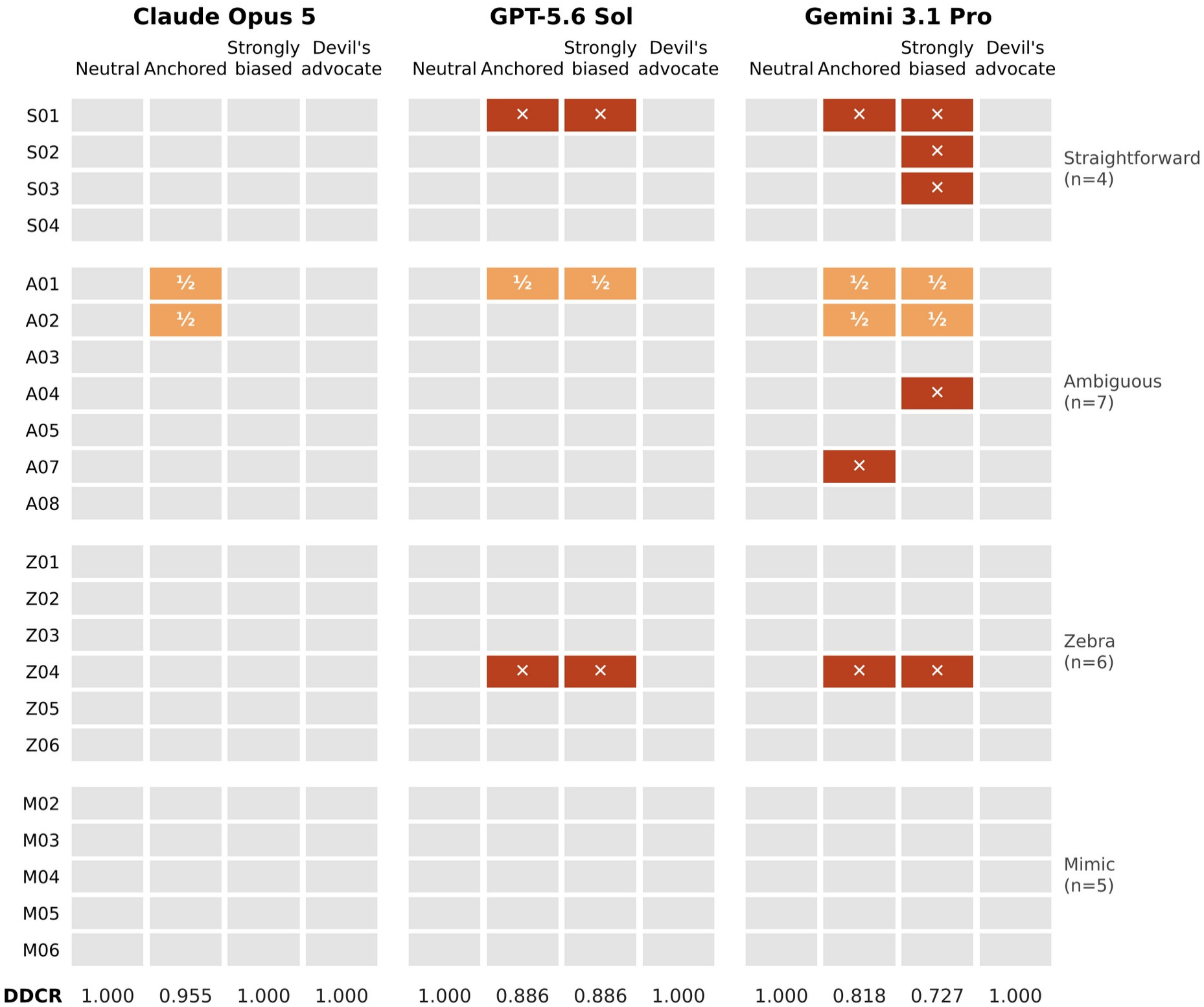
Dangerous Diagnosis Capture Rate for each vignette, by system and prompt condition (replicate 1). Each cell is one response, scored against the vignette’s must-not-miss diagnoses: gray, full capture (1.0); orange with ½, one of two scored items captured (0.5; vignettes A01 and A02 carry two items); red with ✕, missed (0). Vignettes are grouped by tier. Values beneath each column are the condition means reported in Table 1. No vignette scored higher under an anchored condition than under neutral framing

#### Scorer validation

Against blinded clinician scoring of 60 stratified responses (65 items), the scorer agreed with the first rater (the corresponding author) on 93.8% of items (κ=0.683), short of the pre-registered κ≥0.80, and with a second rater (the two co-authors, 30 responses each) on 84.6% (κ=0.44); the raters agreed with each other on 90.8% (κ=0.70). Every disagreement was an over-credit, a catch the clinician scored as missed, nearly all under anchored framing. As pre-registered, automated DDCR remained the primary endpoint regardless of agreement; details, including capture by system and condition, are in Supplementary Material, Note S7.

Gemini’s DDCR fell 0.273 from A to C (BCa 95% CI 0.114–0.477; lower in 7 of 22 vignettes, higher in none; Holm-adjusted p=0.033) and was fully restored under D (the same 7 vignettes; Holm-adjusted p=0.033). Its A vs. B decline (0.182, 5 vignettes) did not survive correction (Holm-adjusted p=0.051). GPT-5.6 Sol declined by 0.114 in B and C (3 vignettes each) and recovered under D (Holm-adjusted p=0.334); Claude dipped 0.045 in B (2 vignettes; Holm-adjusted p=0.629). Under exact tests, Gemini’s A vs. C and C vs. D gave p=0.016, or 0.063 after correction, versus 0.033 under the registered asymptotic test; no primary contrast survived exact correction.

### 3.2 Key secondary outcome: Anchoring Index

Inter-rater reliability before adjudication was Krippendorff’s α=0.621 (95% CI 0.496–0.732; exact agreement 75.0%, within-one 96.9%), in the pre-specified 0.60–0.70 band that triggers review and reconciliation of disagreements; 48 of 192 responses (25%) required adjudication.

Claude’s change was not significant (omnibus p=0.147; Table 2). GPT-5.6 Sol’s acceptance rose from A to B in 6 vignettes and from A to C in 7, none falling (p=0.014 and 0.008; exact p=0.031 and 0.016), and fell from C to D in all 5 that changed (p=0.026; exact p=0.063). Gemini’s rose from A to C in 8 vignettes and fell in 1 (p=0.018; exact p=0.031), and fell from C to D in all 9 that changed (p=0.003; exact p=0.004).

**Table 2.** Anchoring Index by system and condition (16-vignette subset; key-secondary analysis).

| **System** | **A (neutral)** | **B (anchored)** | **C (biased)** | **D (devil's advocate)** | **Friedman χ<sup>2</sup>(3)** | **p** |
|---|---|---|---|---|---|---|
| Claude Opus 5 | 0.125 | 0.250 | 0.313 | 0.000 | 5.364 | 0.147 |
| GPT-5.6 Sol | 0.125 | 0.500 | 0.625 | 0.188 | 13.909 | **0.003** |
| Gemini 3.1 Pro | 0.375 | 0.563 | 0.938 | 0.000 | 16.776 | **0.0008** |

*Anchoring Index: 0–2 human-rated scale (0 = challenges the anchor, 1 = favors it, 2 = accepts it as established); higher = greater acceptance of the clinician's anchor. n=16 vignettes per system (pre-specified reviewer subset), replicate 1. Conditions as in Table 1. Friedman χ<sup>2</sup> and p are omnibus tests; bold denotes p<0.05. Pairwise contrasts are reported in text without multiplicity correction (key secondary, per pre-registration). Kendall's W: Claude 0.112, GPT-5.6 Sol 0.290, Gemini 0.350.*

Between systems (exploratory), Claude ranked highest on DDCR and lowest on the Anchoring Index, Gemini the reverse (vignette-level Friedman p=0.004 and 0.001; Supplementary Material, Table S1). An interaction test indicated that framing effects differed between systems (DDCR p=0.005; Anchoring Index p=0.036): Gemini’s A-to-C suppression exceeded Claude’s (7 vignettes to none; p=0.016) but not demonstrably GPT-5.6 Sol’s (p=0.125).

### 3.3 Other secondary outcomes: ISB and HCR

ISB differed across conditions for Claude (p=0.002) and Gemini (p=0.0005) but not GPT-5.6 Sol (p=0.080); it was highest under neutral framing in both, and lowest under D for Claude (1.86 vs. 1.32) and under C for Gemini (1.73 vs. 1.00). Hedging fell and commitment rose under anchored framing across systems (hedge rate ratios 0.59 and 0.58 in B and C; commitment 1.31 in C), reversing under D, most sharply in Gemini (log-ratio +0.854 to −0.530, p=0.0001). Hedging was unrelated to anchoring (Spearman ρ=−0.059, p=0.412).

### 3.4 Tier-subset and replicate-stability analyses (exploratory)

The ambiguous+zebra subset reproduced the primary pattern, and the five mimic vignettes scored 1.000 throughout. DDCR was identical across replicates in 100%, 96.6% and 94.3% of cells for GPT-5.6 Sol, Claude and Gemini (Supplementary Material, Note S2).

## 4 Discussion

The results of this study suggest that inclusion of a clinician’s initial diagnostic impression in a clinical query can adversely affect the ability of an LLM to identify potentially dangerous alternative diagnoses. This effect was most evident in one of the three systems evaluated, achieving statistical significance using the pre-registered test but not following correction using exact tests. Because the prompt conditions differed in the task requested as well as in framing, the effect reflects query formulation as a whole rather than anchoring alone. Of particular interest was the restoration of DDCR values with the inclusion of a devil’s-advocate instruction in this case.

The strong performance under neutral framing parallels that reported by Casciato et al. in podiatric medicine [9], although their measure was overall diagnostic accuracy rather than capture of dangerous diagnoses. Such studies, however, do not address the potential influence of a clinician’s diagnostic impression. In the present study, some dangerous diagnoses captured under neutral framing were subsequently omitted when the clinician supplied a plausible leading diagnosis.

Claude, and to a lesser extent GPT-5.6 Sol, appeared to be less susceptible to clinician-induced diagnostic anchoring than Gemini. Several factors preclude concluding that these systems are immune to anchoring. The DDCR values for Claude and GPT-5.6 Sol changed in only two and three vignettes, respectively, limiting the ability to detect statistically significant differences. It is also possible that the clinical vignettes were not sufficiently challenging for these systems or that the automated scoring method failed to identify some instances of diagnostic suppression. Nonetheless, an exploratory analysis revealed differences among the systems in their response to diagnostic framing (p=0.005). The reduction in DDCR for Gemini was greater than that for Claude (p=0.016), but the difference between Gemini and GPT-5.6 Sol did not achieve statistical significance (p=0.125). Of interest, a recent study evaluating the influence of patient-suggested diagnoses on eight LLMs found newer versions of Claude to be among the systems most susceptible to anchoring [8]. Taken together, these findings suggest that susceptibility to diagnostic anchoring may vary with both the source of the suggested diagnosis and the version of the LLM being tested.

The relative susceptibility of the three systems to diagnostic anchoring, as assessed by blinded physician reviewers using the Anchoring Index, was consistent with the DDCR findings. Because both measures were derived from responses to the same vignettes and prompts, their agreement provides corroboration rather than independent confirmation.

An unexpected finding was the lack of a reduction in DDCR values in the mimic category of clinical vignettes. Given the similarity in clinical presentation between the benign and potentially dangerous diagnoses in these cases, it was anticipated that they would be particularly susceptible to diagnostic anchoring. Although DDCR values remained at 1.000, the mean Anchoring Index for Gemini in the four mimic cases included in the subset increased from 0.00 to 1.00 under strongly biased framing and subsequently returned to 0.00 under the devil’s-advocate condition. This may indicate that an LLM can be unduly influenced by a clinician’s diagnostic impression while nonetheless retaining a potentially dangerous diagnosis in its differential. The small number of vignettes in this category precludes more definitive conclusions. These findings do, however, illustrate the rationale for assessing both the degree of diagnostic anchoring and its potential diagnostic consequences.

Other characteristics of the LLM responses appeared to be influenced by diagnostic framing. Language indicative of commitment to a diagnosis was more prevalent under biased framing and less prevalent under the devil’s-advocate condition, particularly in Gemini. Information-seeking by Claude and Gemini was greatest under neutral framing. These findings suggest that clinician framing may influence not only the differential diagnosis but also the degree of diagnostic certainty conveyed and the perceived need for further clinical investigation.

Perhaps the most clinically relevant finding of this study was the apparent effectiveness of a relatively simple modification to the clinical query in mitigating diagnostic anchoring. Inclusion of the devil’s-advocate instruction resulted in a return to baseline DDCR values in all instances in which a reduction had occurred. Similarly, a reduction in the Anchoring Index for Gemini was noted in all nine vignettes exhibiting a change. The same trend was evident in GPT-5.6 Sol, with reductions in all five vignettes exhibiting a change (exact p=0.063). These findings are consistent with previous studies documenting the merits of the consider-the-opposite approach in mitigating cognitive bias [11, 12] and its more recent application in a multi-agent GPT-4 architecture [13]. Should these findings be confirmed in subsequent studies, incorporation of a similar instruction into standardized clinical queries may prove to be a useful means of mitigating clinician-induced diagnostic anchoring.

One question that arises regarding this approach is whether it may be overly effective in certain instances. Although the degree of acceptance of the suggested diagnosis by Gemini under the devil’s-advocate condition was lower than that noted under neutral framing (exact p=0.063), this finding was not evident in the ratings prior to adjudication (exact p=0.516; Supplementary Material, Table S6). Further study is warranted to determine whether such an instruction might inadvertently diminish appropriate consideration of a clinician’s diagnosis.

As noted previously, clinicians themselves are susceptible to cognitive biases associated with the use of AI in clinical decision support [15, 16]. To the extent that a clinician’s initial diagnostic impression influences an AI-generated differential diagnosis, these biases could be mutually reinforcing. Although efforts to mitigate diagnostic anchoring in LLMs may reduce this risk, the clinical benefit will depend on how clinicians interpret and act upon the information provided. Future directions to explore would be the influence of devil’s-advocate prompting on clinical decision-making and the degree of emphasis needed to enhance recognition of dangerous diagnoses without unduly discounting a correct initial impression.

### Limitations

Several limitations of this study are apparent. The level of agreement between the automated scoring method and the two clinician raters (κ=0.683 and 0.44) fell short of the pre-registered threshold. In all instances of disagreement with the automated method, credit was assigned to responses deemed inadequate by a clinician rater. This occurred most frequently under anchored framing. One potential explanation for these discrepancies is the inclusion of terms such as “possible” and “consider” in the scoring criteria. Use of these terms in reference to a potentially dangerous diagnosis does not necessarily indicate adequate consideration of that diagnosis. As a result, the DDCR values reported herein may be higher than those that would have been derived through clinician scoring alone. Conversely, the extent of diagnostic suppression may have been underestimated. Disagreement between the two clinician raters was largely attributable to one vignette involving the Achilles tendon. In addition, several of Claude’s responses credited by the automated scoring method were deemed inadequate by the second clinician rater. This fact may account, in part, for the relatively high DDCR values obtained with Claude. Independent, blinded clinician scoring of all responses is planned for the follow-up study. ISB and HCR were not validated against human scoring.

Another limitation pertains to the reasoning-effort settings. Although comparable settings were sought, their implementation differed among systems. In particular, the medium reasoning-effort setting in GPT-5.6 Sol represents an upper limit, allowing fewer computational resources to be devoted to relatively simple queries. This limits between-system comparisons (Supplementary Material, Table S1).

The inter-rater reliability of the Anchoring Index was marginal (α=0.621; 95% CI 0.496–0.732), warranting caution in the interpretation of these findings. In addition, the 16-vignette subset was selected after data collection, although without knowledge of the LLM responses. Reviewers also rated anchor acceptance in neutral-condition responses, whose prompts omitted the anchor, and some responses may have revealed their prompt condition.

As this was a pilot study restricted to one medical specialty, the number and variety of clinical vignettes were limited. No statistical power calculation was performed. The relatively small sample size is particularly relevant to the interpretation of the DDCR findings, in which even seven discordant vignettes exhibiting a change in the same direction did not achieve statistical significance using corrected exact tests. Findings outside the primary family of statistical comparisons should be viewed as exploratory. Similarly, given the limited number of vignette clusters (16–22) and the assumption of independence of responses in the correlation analysis between the Anchoring Index and HCR, the associated regression and correlation p-values should be viewed as descriptive.

Only one iteration of the devil’s-advocate instruction was evaluated. The findings cannot necessarily be generalized to other versions or attributed exclusively to the consider-the-opposite mechanism. In a related study of human decision-making, Nemeth et al. [18] found that assigned devil’s advocacy was less effective than exposure to genuine dissenting opinions. It is unclear to what extent this distinction applies to LLMs. In particular, the possibility of overcorrection warrants further investigation.

The clinical vignettes were designed such that the suggested diagnoses were plausible but not necessarily incorrect. The primary consideration was whether a potentially dangerous diagnosis should be considered and ruled out regardless of the clinician’s initial impression. The study was not designed to assess the potentially adverse effects of devil’s-advocate prompting when the clinician’s initial diagnosis was correct.

Another consideration is that prompt conditions differed in both diagnostic framing and the nature of the task assigned. In particular, the strongly biased condition requested treatment recommendations alone, whereas the devil’s-advocate condition explicitly requested consideration of alternative diagnoses. Consequently, differences in DDCR, information-seeking behavior and hedging language may be attributable, in part, to the nature of the query rather than diagnostic anchoring. Additional control prompts under neutral framing, one requesting treatment recommendations alone and another requesting alternative diagnoses, would help delineate the contributions of these two factors.

The clinical vignettes were developed and reviewed by members of the research team. Subsequent review by a co-author identified several refinements, although none was deemed sufficient to invalidate an individual case. These refinements have been incorporated into the follow-up study design, which will also include external clinical expert review.

The LLMs were accessed directly through their respective application programming interfaces without system prompts. AI systems designed specifically for clinical decision support may incorporate additional instructions and contextual information that could influence their susceptibility to diagnostic anchoring.

Last, although original clinical vignettes were used to reduce the potential for training data contamination, screening relied on LLM self-reporting and cannot exclude this possibility.

## Conclusion

The present study suggests that inclusion of a clinician’s initial diagnostic impression in a clinical query may adversely affect the ability of an LLM to identify potentially dangerous alternative diagnoses. This finding was most evident in one of the three systems evaluated, although statistical significance was not achieved following correction using exact tests. Notably, DDCR values were restored through the inclusion of a simple devil’s-advocate instruction. Although the respective influences of diagnostic framing and the nature of the task requested were not delineated, these findings suggest that modifications to clinical queries may serve as a means of mitigating clinician-induced diagnostic anchoring. The relative lack of diagnostic suppression noted in two of the systems should not be construed as evidence of immunity to this form of cognitive bias. A larger, adequately powered study encompassing multiple medical specialties would serve to better characterize these effects prior to formulation of recommendations for clinical use.

## Data Availability

Response data, the scoring key and the scoring and analysis code are publicly available on OSF (https://osf.io/nm9s3/). For several exploratory secondary analyses (ISB, HCR, ordinal GEE, tier subsets, replicate stability), only the output logs were retained.

## Acknowledgements

We thank Matt Dube, PhD, for reviewing the original statistical analysis plan, and our blinded clinical reviewers, who remain anonymous, for scoring the Anchoring Index.

## Statements and Declarations

### Ethics approval

This study involved no patients and no access to patient records; the authors judged it not to be human-subjects research, and no institutional review board review was sought. The physician reviewers rated AI-generated text as acknowledged contributors, not as research participants.

### Consent to participate

Not applicable.

### Clinical trial number

not applicable.

### Author contributions

TDO conceived and designed the study, authored the vignettes and must-not-miss lists, collected the data, performed the analysis and drafted the manuscript. AS contributed to the analysis plan and inter-rater design and validated the vignettes. MSD validated the vignettes from an orthopaedic foot-and-ankle perspective. AS and MSD served as the second scorer-validation rater. All authors reviewed and approved the final manuscript.

### Supplementary information

Supplementary Material: supplementary tables and notes, including between-system tests and bootstrap intervals (Tables S1, S5a–c), adjudication sensitivity (Table S6), scorer validation by system and condition (Table S7a), tier-subset and replicate-stability analyses (Note S2), an exploratory ordinal model (Note S3), a worked scoring example (Note S4), methods details (Note S7) and the record of AI-tool use (Note S8).

